# CAMPfier: A Plasma-based Logistic Regression Model for Cyclin E1 Amplification Detection in High-Grade Serous Ovarian Carcinoma

**DOI:** 10.64898/2026.12.29.26371187

**Authors:** Therese Hoang, Miriam M. Yeung, Difei Huang, Lauren Tjoeka, Chirag Manoj, Katrina Karapanos, Laura Kirby, Will Figgett, Ahwan Pandey, Sarah-Jane Dawson, David D.L. Bowtell, Stephen Q. Wong, Elizabeth L. Christie, George Au-Yeung

## Abstract

*Cyclin E1 (CCNE1)* amplification is associated with homologous recombination proficiency, primary platinum resistance, and poor prognosis in high-grade serous ovarian cancer (HGSC). Identification of patients suitable for *CCNE1-*targeted trials currently requires tumor tissue, which often is limited to a single timepoint, and may not capture tumor heterogeneity. To address this gap, we developed CAMPfier, a logistic regression model, to detect *CCNE1* amplification from shallow whole-genome sequenced cell-free DNA (cfDNA). A cohort of 56 plasma samples from 44 HGSC patients with tissue-confirmed *CCNE1* status was used for the training and cross-validation of CAMPfier, which achieved a sensitivity of 84% and specificity of 88%. We demonstrate that CAMPfier offers a clinically scalable and non-invasive alternative to tumor tissue testing for patient stratification in *CCNE1*-targeted trials.

**Significance:** *CCNE1* amplification identifies a subset of HGSC patients with poor prognosis. Although targeted treatments are emerging, detection currently relies on testing tumour tissue. We developed CAMPfier, the first model to detect *CCNE1* amplification in blood, offering a less-invasive and repeatable approach to identify patients for future targeted trials.

## Introduction

High-grade serous ovarian carcinomas (HGSC), arising from the epithelial cells of the fallopian tube, ovary and peritoneum, constitute the majority of ovarian cancer cases^1^. Primary treatment for patients with HGSC routinely comprises cytoreductive surgery and platinum-based chemotherapy, achieving consistently favourable initial response rates, however up to 70-80% of patients are ultimately expected to develop treatment resistance^2,3^. Platinum-sensitive patients (platinum free interval (PFI) ≥ 6 months, PS-HGSC), the majority of whom have homologous recombination (HR) deficient tumors, typically have improved survival rates compared to their platinum-resistant or refractory counterparts (PR-HGSC; PFI < 6 months), who more commonly harbour a functional HR repair pathway^4^.

*CCNE1* gene amplification occurs in 15-20% of HGSC and is highly enriched in PR-HGSC^5,6^. Cyclin E1 plays a pivotal role in the G1 to S phase transition of the cell cycle and its dysregulation can lead to premature S-phase entry, causing replication fork collapse and cell death^7^. In HGSC tumorigenesis, *CCNE1* amplification predominantly occurs as an early clonal event in a *TP53* mutant context, leading to unimpeded cell proliferation despite sustained replication stress and DNA damage^6,8,9^. Gene amplification is consistently accompanied by overexpression of the encoded cyclin E1 protein and associated with primary platinum resistance and poor prognosis^8,10^. Considering its prevalence in HGSC and association with platinum resistance, identifying effective treatments for *CCNE1*-amplified tumors would provide significant clinical benefits to this patient population with critical unmet needs^11^.

Recent studies have explored exploiting the replication stress inherent to *CCNE1-*driven tumors by targeting binding partners and downstream regulators, including CDK2, WEE1, AKT and PK-MYT1^12–18^. Inhibition of the WEE1 kinase by adavosertib, which regulates the G2-mitotic checkpoint, has shown beneficial response rates as a monotherapy^12,19^. Phase II studies by Fu and colleagues and Au-Yeung and colleagues reported overall response rates (ORR) of 36-53% for adavosertib in patients with *CCNE1*-amplified tumors, highlighting distinct therapeutic sensitivities in this cohort^12,19^. Cyclin E1 has historically been considered “undruggable” by conventional small-molecule inhibitors. Advances in targeted protein degradation, including PROTACs and molecular glue degraders, now provide a means of targeting the protein directly, with agents currently in preclinical development, thereby expanding the *CCNE1-*directed treatment pipeline^20,21^. This in turn increases the requirement for less invasive patient selection methods that enable repeated sampling and disease response monitoring.

Identifying patients with *CCNE1* amplified tumors for clinical trials has predominantly relied on techniques such as fluorescence in-situ hybridisation (FISH) and chromogenic in-situ hybridisation (CISH)^22^. These assays represent the established gold standard, but they require tumor tissue and are not used routinely in clinical practice for *CCNE1* assessment. Pre-treatment tumor material is limited as neoadjuvant chemotherapy (NACT) use is common in HGSC management, and during disease recurrence, surgery and biopsies are rarely performed^23^. Liquid biopsies examining circulating tumor DNA (ctDNA) have emerged as a complementary and less-invasive alternative in circumstances where tumor tissue is unavailable, and have the advantages of simple serial sampling and assessment of tumor heterogeneity^24,25^.

ctDNA has been explored across several settings in HGSC clinical management, including for prognostication and the prediction and monitoring of treatment response^25–28^. These studies frequently leverage Next Generation Sequencing (NGS) to profile genome-wide copy number alterations (CNAs), and this utility is now reflected in commercial plasma-based targeted sequencing assays, some of which report *CCNE1* copy number. These include the TruSight Oncology 500 ctDNA assay (TSO500 ctDNA; Illumina, San Diego) and AlphaLiquid 100 (IMBdx, Seoul). Low-coverage or shallow WGS (sWGS) is considerably more cost-effective and requires less DNA input than targeted NGS. Commonly adapted from commercial non-invasive prenatal testing (NIPT) platforms, these approaches have been applied to detect CNAs in cell-free DNA (cfDNA), including chromosome 19 gains and *CCNE1* amplification^29,30^. However, many of these studies lack matched tumor tissue comparators with CISH/FISH data and consequently, no clinically grounded threshold for calling *CCNE1* amplification status from liquid biopsy has been established. Reliable copy number calling in the *CCNE1* amplicon also requires methodological considerations, given the known technical challenges of sequencing chromosome 19^31,32^. This is primarily due to the high GC content and gene density across this region which contributes to sequence repetitiveness and reduced read mappability^33^. Plasma-based *CCNE1* detection therefore represents a critical gap and remains disconnected from the tissue-based amplification threshold of ≥ 8 *CCNE1* copies per cell that governs patient selection on targeted trials^9^.

To address this, we performed sWGS on plasma cfDNA from patients with HGSC and used matched tissue FISH status as tumor-informed labels to develop CAMPfier. CAMPfier is a logistic regression model that predicts *CCNE1* amplification from log2 segmentation values at the *CCNE1* locus. We demonstrate that CAMPfier accurately discriminated *CCNE1* amplified from non-amplified cfDNA samples and additionally explored droplet digital PCR (ddPCR) as an orthogonal comparator.

## Results

### Study cohort

Plasma samples from 44 patients with histologically confirmed HGSC were selected from two studies (Figure 1). Plasma samples (n = 20) from 20 patients on the IGNITE clinical trial^12^, which selected patients with tumor *CCNE1*-amplification or over-expression, were collected prior to treatment initiation (Supplementary Fig. S1). A further 24 patients with HR-deficiency were recruited through the Australian Ovarian Cancer Study (AOCS), contributing 36 plasma samples collected across multiple timepoints. The clinical characteristics of the 44 patients are summarised in Table 1. We also made use of 67 plasma samples from healthy, cancer-free individuals to form a panel of normals (PoN).

**Figure 1.**
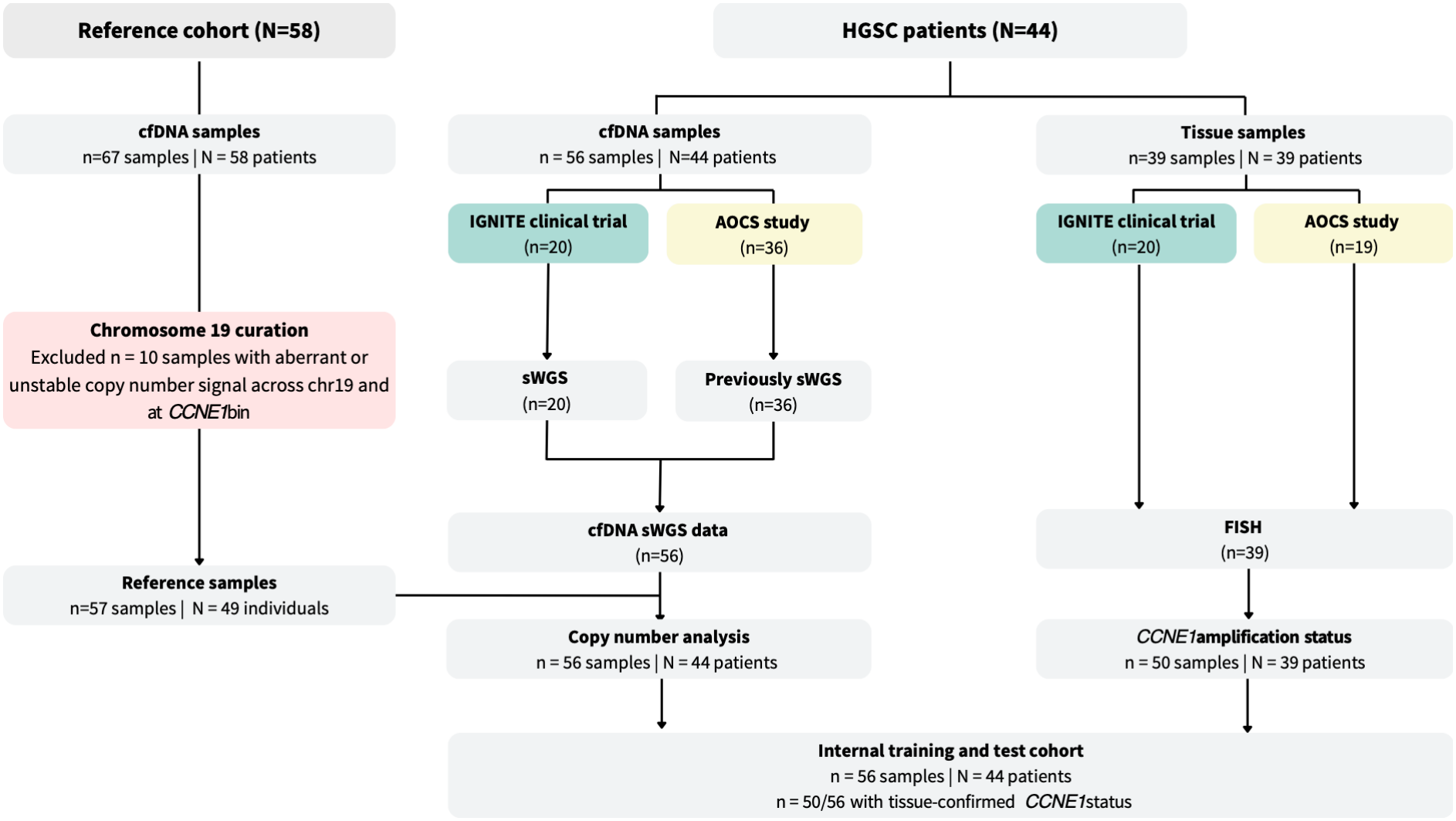
Study cohort and sample overview. A total of 56 cfDNA samples from 44 patients with HGSC were included from two clinical studies: the IGNITE clinical trial and the AOCS study. Shallow WGS was performed on all samples and copy number analysis was performed according to the workflow described in Figure 5. A reference cohort (left) consisting of 67 cfDNA samples from 58 healthy (cancer-free) individuals was curated to 57 samples from 49 individuals, forming the baseline panel of normals for downstream copy number analyses. FISH was performed on primary tumor tissue **obtained** from 39/44 HGSC patients to determine *CCNE1* amplification status, providing tissue-derived amplification labels for 50/56 cfDNA samples.

**Table 1.** Clinical characteristics of study cohort.

|  | **CyclinE1 Amplified<br>(N=16)** | **CyclinE1 Non-amplified<br>(N=23)** | **Unknown<br>(N=5)** | **Overall<br>(N=44)** |
|---|---|---|---|---|
| **Age at diagnosis (years)** |  |  |  |  |
| Median [Min, Max] | 67.5 [53.0, 82.0] | 52.3 [35.3, 80.4] | 63.9 [46.4, 70.4] | 60.0 [35.3, 82.0] |
| **Histological Subtype** |  |  |  |  |
| Serous | 16 (100%) | 23 (100%) | 4 (80.0%) | 43 (97.7%) |
| Adenocarcinoma | 0 (0%) | 0 (0%) | 1 (20.0%) | 1 (2.3%) |
| **FIGO Stage** |  |  |  |  |
| IA | 0 (0%) | 0 (0%) | 1 (20.0%) | 1 (2.3%) |
| IIA | 1 (6.3%) | 0 (0%) | 0 (0%) | 1 (2.3%) |
| IIC | 0 (0%) | 0 (0%) | 1 (20.0%) | 1 (2.3%) |
| III | 0 (0%) | 3 (13.0%) | 1 (20.0%) | 4 (9.1%) |
| IIIA | 1 (6.3%) | 1 (4.3%) | 0 (0%) | 2 (4.5%) |
| IIIB | 1 (6.3%) | 0 (0%) | 0 (0%) | 1 (2.3%) |
| IIIC | 7 (43.8%) | 12 (52.2%) | 1 (20.0%) | 20 (45.5%) |
| IV | 4 (25.0%) | 5 (21.7%) | 1 (20.0%) | 10 (22.7%) |
| IVB | 2 (12.5%) | 0 (0%) | 0 (0%) | 2 (4.5%) |
| Unknown | 0 (0%) | 2 (8.7%) | 0 (0%) | 2 (4.5%) |
| **Number of prior chemotherapy lines** |  |  |  |  |
| Median [Min, Max] | 2.00 [1.00, 6.00] | 3.00 [1.00, 8.00] | 3.00 [2.00, 5.00] | 3.00 [1.00, 8.00] |
| **CyclinE1 copy number per cell** |  |  |  |  |
| Median [Min, Max] copies | 13.7 [8.60, 25.6] copies | 2.60 [1.50, 7.80] copies | NA [NA, NA] copies | 4.50 [1.50, 25.6] copies |

Primary archival formalin fixed, paraffin embedded (FFPE) tumor specimens were available for 39 of 44 patients, corresponding to 50/56 cfDNA samples. We assessed *CCNE1* copy number in the tumor tissue using FISH. The median FISH-derived *CCNE1* copy number across the cohort ranged from 1.5 – 25.6 copies per cell, with a median of 4.5 (Table 1). Overall, *CCNE1* amplification (as defined by ≥ 8 copies) was identified in 30% (17/56) of the cohort, with 59% (33/56) non-amplified and the remaining 11% (6/56) without a tissue-determined status (Figure 2A). The AOCS samples contributed primarily to the *CCNE1* non-amplified group, however, we did observe one patient from this cohort who was both *CCNE1* amplified and carried a germline *BRCA1* mutation (Figure 2A). Our cohort contained a higher proportion of *CCNE1* amplified samples relative to the TCGA-OV^8^ and ICGC cohorts^10,34^ (Figure 2B), reflecting our study’s enrichment for *CCNE1* amplified patients pre-screened for the IGNITE trial.

**Figure 2.**
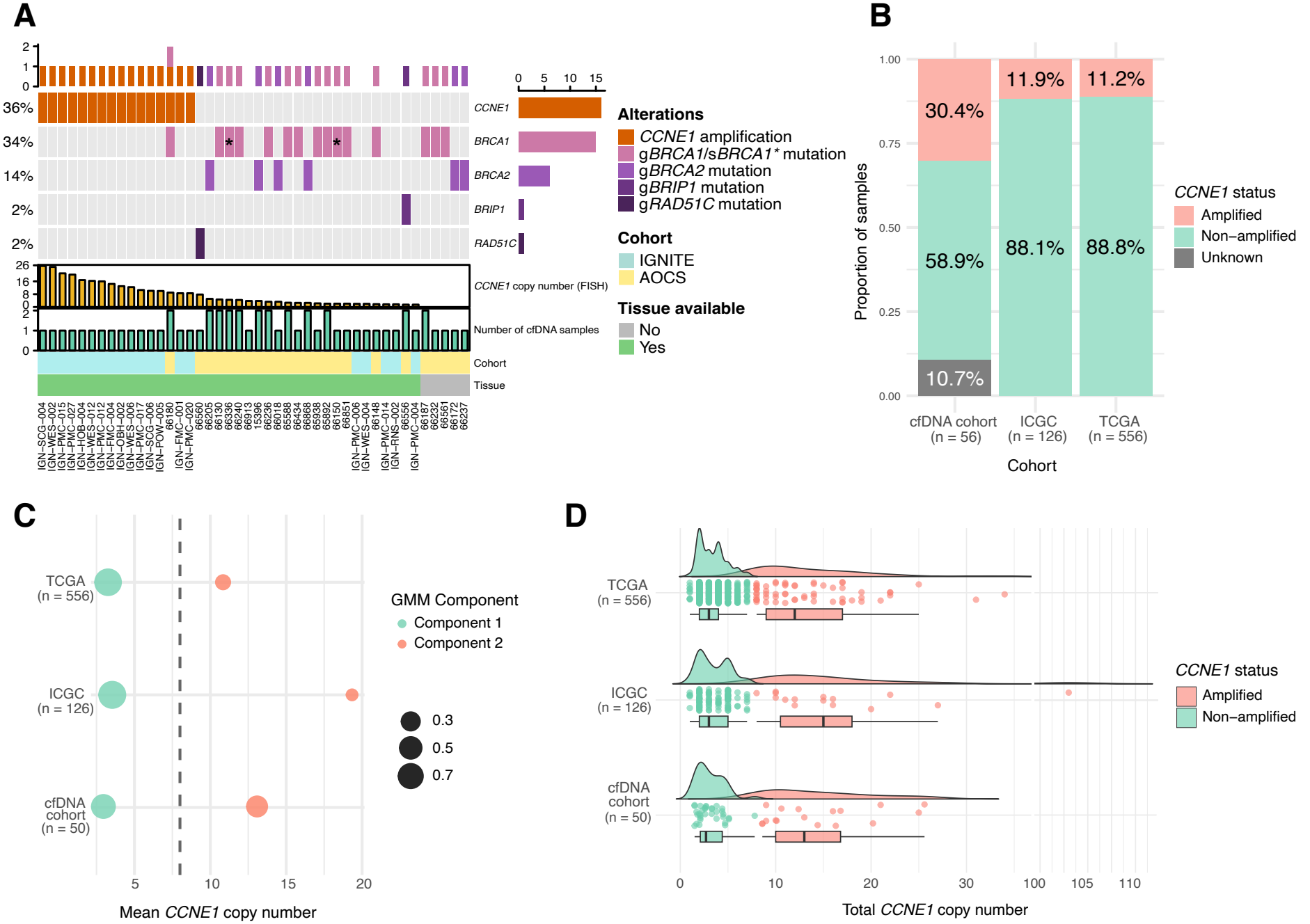
Internal cohort characteristics reflect population-level patterns of CCNE1 amplification. (A) Top: oncoprint of somatic and germline variants in *CCNE1* and HR-pathway genes (*BRCA1, BRCA2*, *BRIP1, RAD51C*) across 44 patients (n = 56 cfDNA samples); the right-hand bar chart shows the frequency of alterations across the cohort. Bottom: tumor-derived *CCNE1* copy number (yellow) and number of cfDNA samples each patient contributed (light blue). (B) Proportion of *CCNE1-*amplified (red), and non-amplified (green) samples in the TCGA-OV (n = 556), ICGC (n = 126) and internal cfDNA cohort (n = 44). Amplification was defined as **≥** 8 copies of *CCNE1*, where total copy number was derived from SNP array (TCGA-OV), WGS (ICGC), and tumor FISH mean copies per cell data (cfDNA cohort), respectively (see Supplementary Methods). (C) Cross-cohort comparison of GMM component means for the TCGA-OV, ICGC and cfDNA cohorts identified a low copy number component (component 1, green) and a high copy number component (component 2, red). Points represent the mean copy number of each component, with size proportional to the fraction of samples assigned to that component. The dashed line indicates the amplification threshold of 8 copies. The six cfDNA samples without tissue FISH were excluded. (D) Raincloud plots describe the distribution of *CCNE1* copy number across the TCGA-OV, ICGC and cfDNA cohorts, stratified by amplification status (amplified, red; non-amplified, green). Each cohort panel comprises a density plot (top), individual sample points (middle) and a boxplot (bottom) with the center line representing the median and box boundaries reflecting the interquartile range. Whiskers extend to the most extreme values within 1.5 times the interquartile range. The six cfDNA samples without tissue FISH were excluded.

### Assessment of *CCNE1* copy number in cfDNA

sWGS was performed on all 56 HGSC cfDNA samples, achieving a median coverage of 3.5X (range = 1.64 – 7.19; Supplementary Table S4). ichorCNA was used to estimate circulating tumor DNA (ctDNA) fraction (i.e. the level of ctDNA in total cfDNA) and QDNAseq was selected for copy number analysis due to its modular bin size configuration^31,35^. The *CCNE1* gene is approximately 12.3 kb (GRCh38; *chr19*:*29,811,991-29,824,312*) and resides within a cluster of several co-regulated genes that are commonly co-amplified in a region typically spanning ∼2 Mb, with broad arm-level amplification also observed in some HGSC patients^5,36–38^. At the amplification threshold of ≥ 8 copies, the minimal detectable focal event involving *CCNE1* spans ∼100 kb. QDNAseq was therefore used to generate log2-transformed, smoothed and normalized read counts at 100 kb bin resolution, which were then segmented to produce segmentation values.

Consistent with previously reported normalization artefacts in chromosome 19, we observed lower log2 copy number ratios across chromosome 19 bins which persisted following GC-content correction and were also present in the PoN cfDNA samples^31,32^ (Supplementary Fig. S2). Before using the PoN as a reference set, we curated it using two sequential steps. First, modified Z-scores were calculated from log_2_ segmentation values across chromosome 19 and at the *CCNE1* bin. To identify outliers, we performed ten training/test iterations using the modified Z-scores and excluded eight of 67 samples with scores ≥ 2 or ≤ -2 in at least four iterations (Figure 3A,B). Two further samples showing instability across subsampling iterations were then removed following the second filtering step (see STAR Methods, Figure 3C-E). Retaining only samples with modified Z-scores centred around zero (n = 57) aimed to minimise the contribution of CNAs and technical artifacts, providing a stable reference set for all downstream copy number analyses.

**Figure 3.**
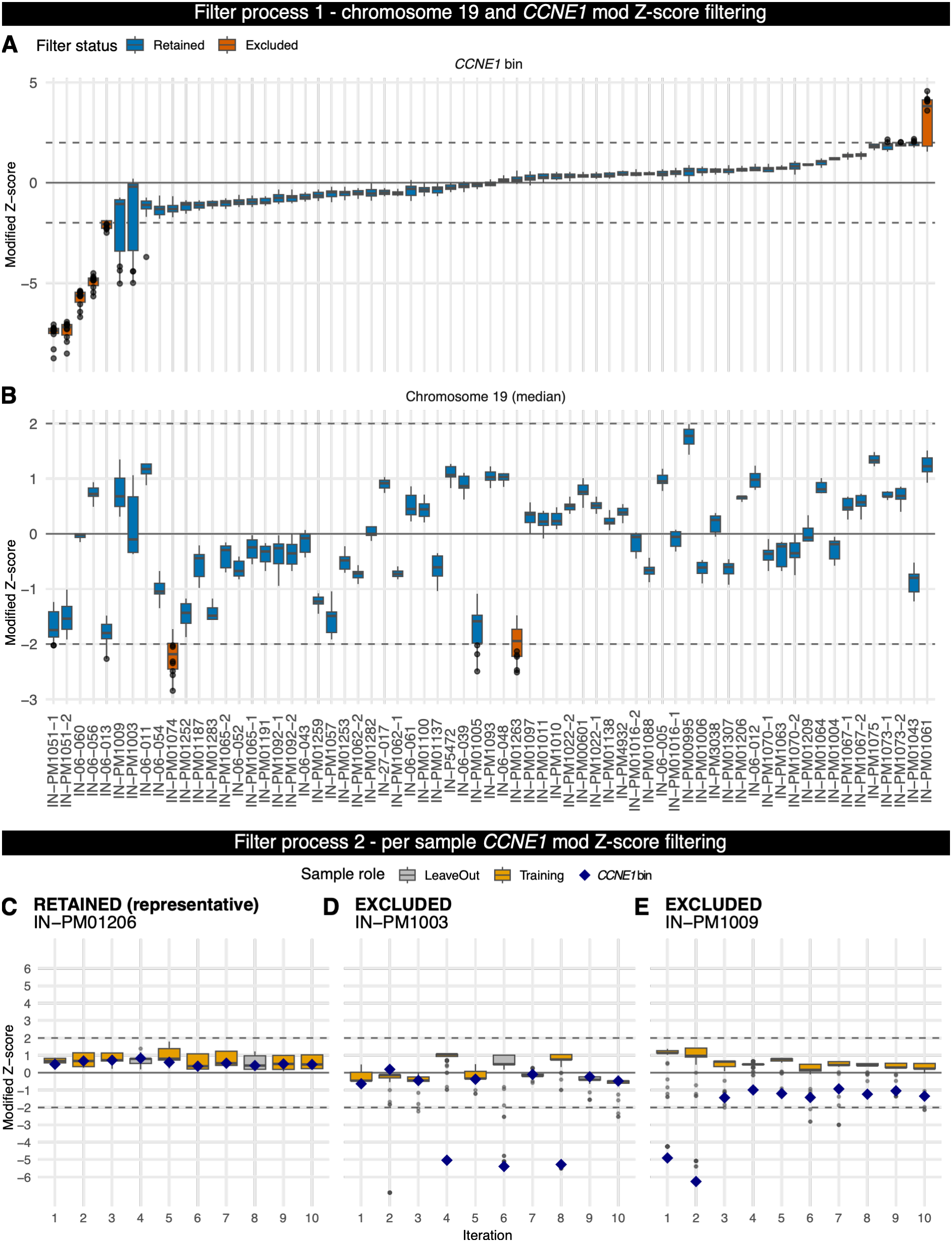
Chromosome 19 Panel of Normal curation. Two-step curation of the healthy PoN (n = 67) to remove samples with aberrant or unstable copy number signal across chromosome 19 or at the *CCNE1* locus. The first filtering step looked at (A) *CCNE1* modified Z-scores and (B) median chromosome 19 modified Z-scores per PoN sample. Points represent each training/test iteration and boxplots are colored by whether the sample was retained (blue, n = 59) or excluded (orange, n = 8) following the first filtering step. Dashed gray lines indicate the ≥ 2 or ≤ -2 modified Z-score exclusion thresholds. (C-E) The second filtering step involved recalculating modified Z-scores across 10 subsampling iterations for the remaining 59 samples. (C) is a representative retained sample and (D and E) are the two samples excluded at this step . Boxplots show the distribution of modified Z-scores across chromosome 19 bins in each iteration, colored by whether the sample was included in the training subset (yellow) or left out (gray). Samples whose *CCNE1* bin (blue diamond) fell outside the ≥ 2 or ≤ -2 thresholds in two or more iterations were excluded. For all panels, the center line of the boxplot represents the median and box boundaries represent the interquartile range. Whiskers extend to the most extreme values within 1.5 times the interquartile range.

### Cohort integration

As sWGS was performed separately, the sequencing metrics were compared between studies prior to cohort integration (Supplementary Fig. S3). The PoNs reflected characteristics expected of a non-cancer cohort, with higher median fragment lengths (PoN = 170bp [IQR = 169bp – 172bp]; AOCS = 166bp [IQR = 163 – 168bp]; IGNITE = 164bp [IQR = 162–166bp]) and negligible ctDNA fraction compared to the HGSC cohorts (median ctDNA fraction; PoN = 0 [IQR = 0 – 0.03]; AOCS = 0.05 [IQR = 0.04 – 0.10]; IGNITE = 0.12 [IQR = 0.04 – 0.18]). Although median fragment length and ctDNA fraction were comparable between IGNITE and AOCS samples [Welch’s two sample t-test, *p =* 0.16 and *p =* 0.086, respectively], median per-sample mean coverage was modestly but significantly higher in AOCS samples (AOCS median coverage = 4.03 [IQR = 3.49 – 4.48]; IGNITE median coverage = 3.02 [IQR = 2.62 – 3.29]; PoN median coverage = 3.18 [IQR = 2.94 – 3.47]; Welch’s two sample t-test, *p =* 0.046, Supplementary Table S4). Benchmarking studies have reported stabilization of CNA detection with ichorCNA, QDNAseq and comparable tools at depths ≥ 3X^39,40^. As both cohorts met this threshold, the observed coverage difference was deemed not to be analytically consequential, and cohorts were integrated for downstream analysis.

### *CCNE1* amplification can be reliably detected in sWGS cfDNA data

To understand the analytical sensitivity of our approach, a dilution series was created for two *CCNE1* amplified HGSC cell lines (AMP_CL-A *CCNE1* TCN = 20 copies, AMP_CL-B *CCNE1* TCN = 8 copies). Genomic DNA isolated from the cell lines was sheared to resemble cfDNA with fragment lengths of ∼167 bp and was spiked into sheared genomic DNA from a non-amplified low-grade serous ovarian cancer cell line, AOCS2^41^ (*CCNE1* TCN = 2) at 0%, 1%, 5%, 10%, 20% and 100%. Log_2_ segmentation values at the *CCNE1* locus increased progressively with amplified cell line fraction, rising above the 0% baseline in the 5% admixture (Figure 4A, Supplementary Table S5). This demonstrated that *CCNE1* copy number amplification signal is detectable by sWGS at admixture levels as low as 5%.

**Figure 4.**
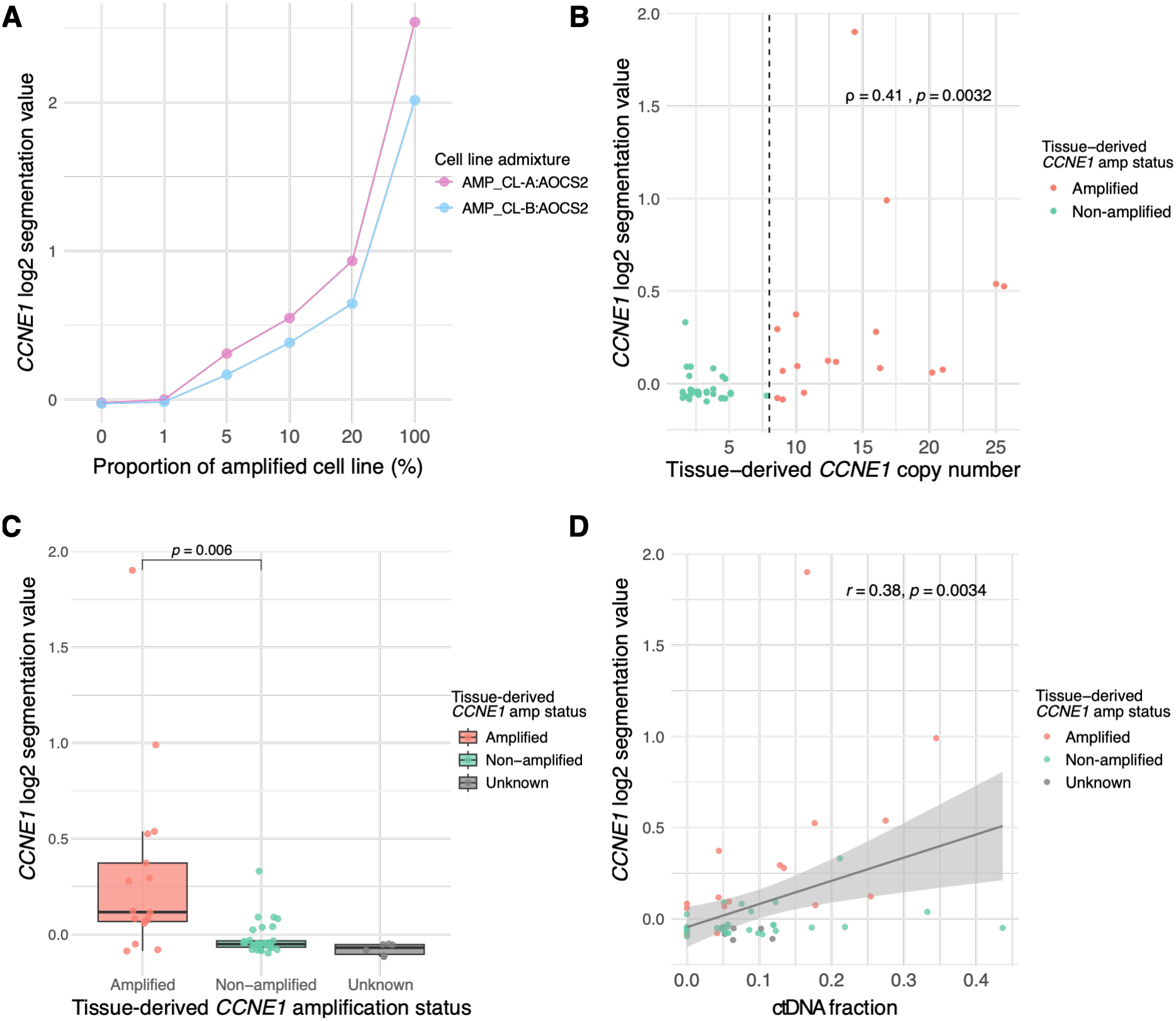
*CCNE1* copy number signal is detectable in cfDNA by sWGS. (A) QDNAseq-derived *CCNE1* log2 segmentation values across the cell line dilution series. Admixtures consisted of increasing proportions (0%, 5%, 10%, 20%, 100%) of sheared DNA from two *CCNE1-*amplified HGSC cell lines (AMP_CL-A, *CCNE1* TCN = 20 copies, purple; AMP_CL-B, *CCNE1* TCN = 8 copies, blue) spiked into a non-amplified low-grade serous ovarian cancer cell line (AOCS2, *CCNE1* TCN = 2 copies). (B) *CCNE1* log2 segmentation values from the cfDNA show a moderate positive correlation with tissue-derived *CCNE1* copy number across 50/56 labelled HGSC samples (amplified, red; non-amplified, green, Spearman’s ρ = 0.41, *p* = 0.0032). The dashed vertical line denotes the tissue *CCNE1* amplification threshold. The six samples without FISH data are not shown. (C) *CCNE1* log2 segmentation values across the cfDNA HGSC cohort, stratified by tissue-derived amplification status (amplified, red; non-amplified, green; unknown, grey). Log2 segmentation values were significantly higher in the amplified than non-amplified group (one-sided Welch’s t-test, *t =* 2.93, *p=* 0.006). The center line represents the median and box boundaries represent the interquartile range. Whiskers extend to the most extreme values within 1.5 times the interquartile range. (D) *CCNE1* log2 segmentation values show a modest positive correlation with ichorCNA-estimated ctDNA fraction across the cfDNA cohort (n = 56; amplified, red; non-amplified, green, Pearson’s *r* = 0.38, *p* = 0.0034). The shaded region represents the 95% confidence interval of the linear regression fit.

A significant and moderate positive correlation was observed between *CCNE1* log_2_ segmentation values determined from sWGS on cfDNA and tumor FISH-derived copy number (Spearman’s ρ *=* 0.41*, p* = 0.0032; Figure 4B). When stratified by tumor amplification status, log_2_ segmentation values were significantly higher in amplified compared to non-amplified samples and remained consistent across 1,000 bootstrapping iterations (Figure 4C, Supplementary Fig. S4; one-sided Welch’s t-test, *t =* 2.93, *p =* 0.006; bootstrapped BCa 95% CI on t-statistic: 1.47 – 4.36). Six AOCS samples without FISH-derived *CCNE1* status clustered with the non-amplified group (Figure 4C), consistent with the known mutual exclusivity between *CCNE1* amplification and HR-deficiency in HGSC^42^. *CCNE1* log2 segmentation values showed a modest positive correlation with ctDNA fraction (Pearson’s *r =* 0.38, *p =* 0.003; Figure 4D) which was also observed in the principal component analysis (PCA) of log2 segmentation values across chromosome 19 bins (Supplementary Fig. S5).

We next explored droplet digital PCR (ddPCR), a cost-effective and moderately high-throughput assay, as an orthogonal method to directly quantify *CCNE1* copy number in cfDNA. In a pilot experiment using 11 cfDNA samples (n = 6 amplified, n = 5 non-amplified), *CCNE1* copy number was calculated from the ratio of concentration of *CCNE1-*positive droplets to the reference gene, *RBM11* on chromosome 21, and corrected for ctDNA fraction (see Supplementary Methods). No significant correlation was observed between the ddPCR-derived copy number with both tissue-derived *CCNE1* copy number and sWGS log_2_ segmentation values (Pearson’s *r =* 0.21, *p =* 0.35 and *r =* 0.24, *p =* 0.29, respectively; Supplementary Fig. S6A and S6B; Supplementary Table S6).

To investigate the reason for the discordance between ddPCR and sWGS-derived copy number, we decided to inspect the reference gene chosen for the ddPCR assay, *RBM11.* The sWGS log_2_ segmentation values corresponding to the *RBM11* bin showed significantly greater variance across the HGSC cfDNA samples (n = 56) than the healthy PoN samples (n = 67) (IQR = 0.020 vs 0.0065; Levene’s test, *p =* 0.001; Supplementary Fig. S6C). We therefore attributed the poor concordance between the different assays to the variable *RBM11* copy number between samples. As another reference gene that was consistently diploid across the HGSC cohort could not be identified, we chose not to pursue ddPCR further. These findings did, however, indicate that copy number quantification using a single reference locus appeared unreliable in our HGSC samples. By normalizing across the genome against a curated PoN, our sWGS approach avoids this dependency, making it better suited for *CCNE1* assessment in recurrent, pre-treated HGSC, where widespread copy number changes leave few reliably diploid reference loci. We therefore proceeded with model development using sWGS-derived log2 segmentation values.

### CAMPfier can accurately predict *CCNE1* amplification status from plasma cfDNA

We trained CAMPfier, a logistic regression model, to predict *CCNE1* amplification status in HGSC cfDNA using log_2_ segmentation values as the sole feature input and tissue-derived amplification status as labels (Figure 5). Stratified Monte Carlo cross-validation (MCVV) was performed across 50 random splits of the cohort (training = 45 samples, test = 11 samples), maintaining the proportion of amplified and non-amplified samples of the original cfDNA population. The six samples without tissue amplification status were retained for model training but omitted from performance calculations. These samples were labelled as non-amplified, consistent with them belonging to the HR-deficient AOCS cohort and with their log_2_ segmentation values grouping with the non-amplified samples.

**Figure 5.**
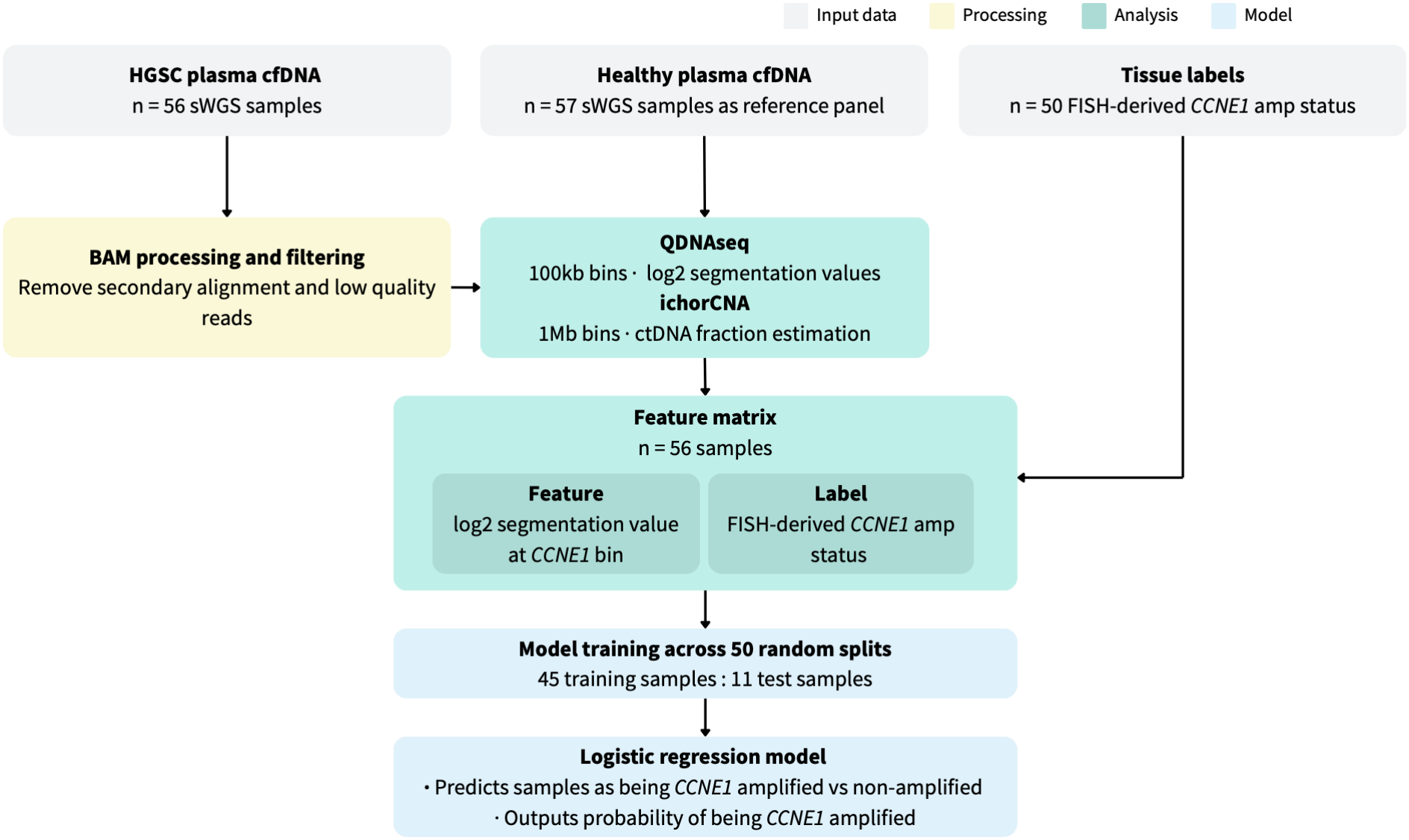
Study workflow to develop a logistic regression model to predict *CCNE1* amplification status. sWGS data from 56 HGSC plasma cfDNA samples were processed alongside the 57 curated PoN reference samples. Log2 segmentation values were derived with QDNAseq for the 100 kb bin containing the *CCNE1* locus, and ctDNA fraction was estimated using ichorCNA. Log2 segmentation values were used as the primary input feature and FISH-confirmed *CCNE1* amplification status as the class labels. A logistic regression model was trained using stratified Monte Carlo cross-validation across 50 iterations. The resulting model, CAMPfier, assigns a discrete amplification status and outputs the probability that a sample is *CCNE1-*amplified.

The aggregated AUC for CAMPfier was 0.83 and the optimal probability threshold was determined to be 0.29. At this threshold, the model achieved a sensitivity of 84% and specificity of 88% when comparing the cfDNA result to the tumor *CCNE1* amplification status (Figure 6A). Of the 50 samples evaluated, CAMPfier identified 40% as amplified and 60% as non-amplified (20/50 and 30/50, respectively; Figure 6B-6C), yielding an overall accuracy of 82% (95% CI = 0.66 – 0.90; Supplementary Table S7). The positive predictive value (PPV) and negative predictive value (NPV) were 70% (95% CI = 0.46 – 0.88) and 90% (95% CI = 0.73 – 0.98), respectively, based on a *CCNE1* amplification prevalence of 30% in the study cohort. The wide PPV confidence interval (46 – 88%) reflects the limited test set size. A significant and moderate positive correlation was observed between CAMPfier prediction probability and tissue-derived *CCNE1* copy number (Spearman’s ρ *=* 0.41, *p =* 0.0032; Figure 6D).

**Figure 6.**
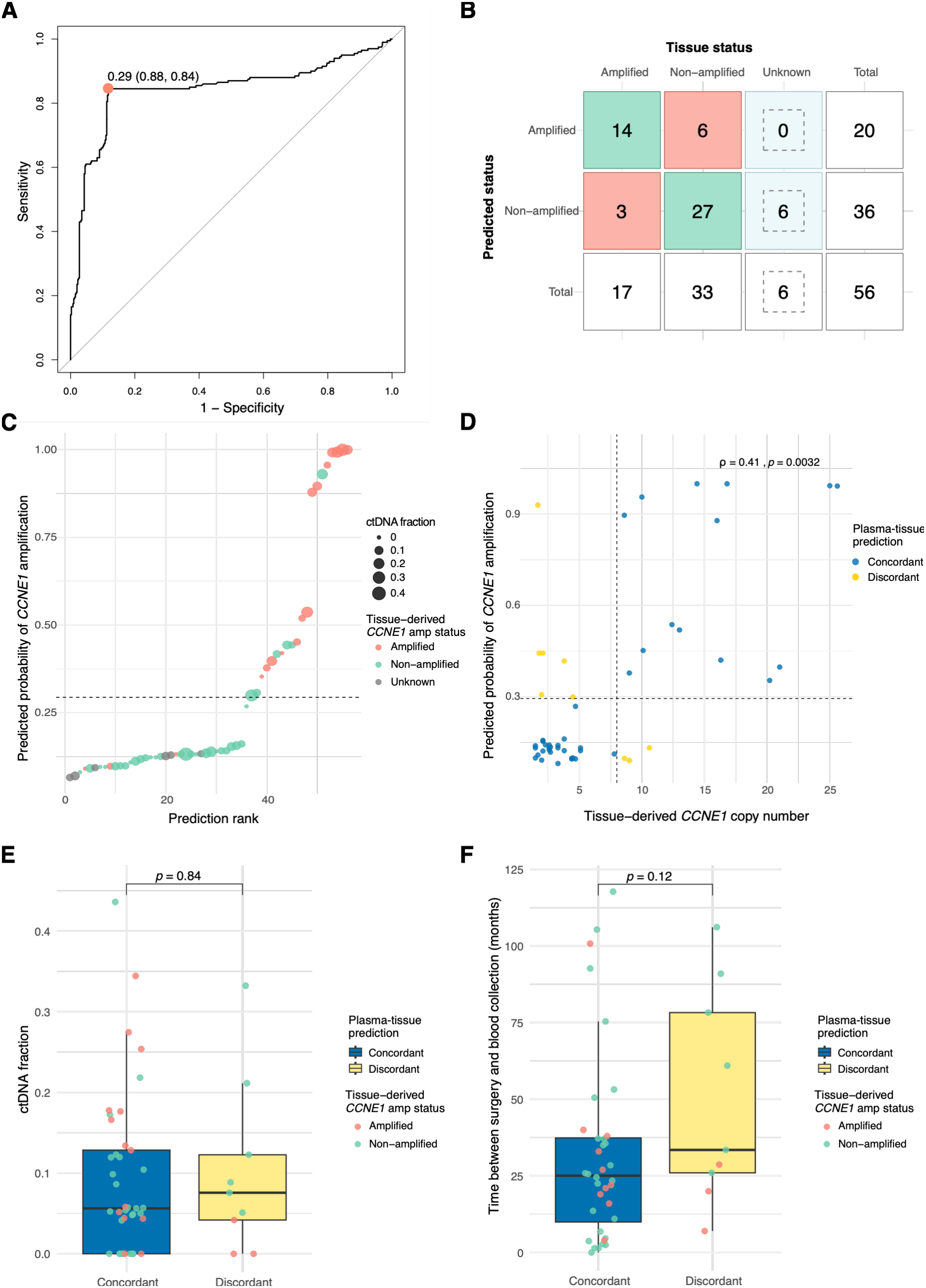
CAMPfier accurately predicts *CCNE1* amplification status from cfDNA. (A) Aggregated receiver operating characteristics (ROC) curve across 50 Monte Carlo cross-validation iterations for a logistic regression model trained with *CCNE1* log2 segmentation values as the primary feature. The model was evaluated for its ability to discriminate *CCNE1* amplified from non-amplified HGSC cfDNA samples (n = 56; AUC = 0.83, sensitivity = 84% and specificity = 88% at the optimal probability threshold (OPT) of 0.29). (B) Confusion matrix of CAMPfier predictions at the OPT versus tissue-derived amplification labels across cfDNA cohort (true positives and negatives, green; false positives and negatives, red). The six samples without tissue FISH data (gray) were retained for model training and labelled as non-amplified but excluded from performance calculations. (C) CAMPfier-predicted probability of *CCNE1* amplification for each sample, in ascending ranked order. The dashed horizontal line indicates the OPT; samples above this line are predicted by CAMPfier to be amplified. Points are colored by tissue-derived labels (amplified, red; non-amplified, green; unknown, grey), with size proportional to ctDNA fraction. (D) CAMPfier-predicted probabilities show a moderate positive correlation with tissue-derived *CCNE1* copy number across the 50 cfDNA samples with tissue FISH data (Spearman’s ρ *=* 0.41, *p =* 0.0032). Points are colored by CAMPfier prediction concordance with its tissue-derived label (concordant, blue; discordant, yellow). The dashed vertical line denotes the *CCNE1* amplification threshold and the dashed horizontal line indicates the OPT; the shaded region represents the 95% confidence interval of the linear regression fit. (E) ctDNA fraction (n = 50) and (F) tissue-to-blood collection interval (n = 45) were investigated in plasma-tissue concordant (blue) and discordant (yellow) samples. Neither variable differed significantly between concordant and discordant groups (Wilcoxon rank-sum test: ctDNA fraction, *p* = 0.84; time interval, *p =* 0.12). Points represent individual samples, colored by tissue-derived *CCNE1* amplification status (amplified, red; non-amplified, green). Both panels exclude the six samples without tissue FISH; panel F additionally excludes five samples for which surgery dates were unavailable.

There were nine samples (9/50, 18%) where the plasma-tissue predictions were discordant. Six were false-positives and the remaining three were false-negatives. To understand what may have contributed to these discordant results, we first examined the ctDNA fractions across these samples. The median ctDNA fraction of the nine discordant samples was 0.07 (range = 0-0.21), with the three false-negative cfDNA samples (samples from patients with an amplified tumor that were predicted to be non-amplified in plasma) having ctDNA fractions <4% (mean = 0.01, range = 0-0.04). However, when comparing ctDNA fractions between concordant and discordant samples, no significant difference was observed (Wilcoxon rank sum test, W = 176, *p* = 0.84, Figure 6E). When ctDNA fraction was included as an interaction term in our model, performance did not improve over the log2 segmentation-only model (AUC = 0.81 vs 0.83; sensitivity = 74% and specificity = 87% at the optimal threshold of 0.38; Supplementary Fig. S7, Supplementary Table S7). As its inclusion did not provide any performance benefits, ctDNA fraction was not included in the final model.

We next examined the interval between tissue and blood collection. Focusing on the samples with known primary surgery dates (n = 45/50; n = 9 discordant and n = 36 concordant), the discordant samples trended towards longer time intervals between surgery (tissue collection) and blood collection than concordant samples (median time difference = 33 months vs 25 months; Figure 6F). However, this did not reach statistical significance (Wilcoxon rank-sum test, W = 107, *p* = 0.12). With respect to the six false-positive cases (cfDNA samples from patients with non-amplified tumors but predicted as amplified in plasma), the median time difference was notably longer at 69 months (range = 26 – 106 months). These patients had received a median of 3.5 lines of prior treatment before having their blood collected (range = 2 – 8 lines).

## Discussion

Tissue-independent detection of *CCNE1* amplification for clinical trial stratification and disease monitoring remains a critical unmet need for patients with HGSC^43^. To our knowledge, this study describes the first plasma-based model for *CCNE1* amplification detection in HGSC that is validated against FISH-derived tissue labels and demonstrated in samples prospectively collected within a clinical study setting. At the high sequencing depths achieved by commercially available targeted assays, copy number estimates are derived from read depth coverage ratios normalised to an internal PoN, without utilizing segmentation algorithms^44,45^. sWGS operates at substantially lower coverage, requiring a more systematic analytical approach to reduce the noise inherent to low-coverage cfDNA data. CAMPfier addresses this by employing QDNAseq-derived log_2_ segmentation values at 100 kb resolution, increasing sensitivity to focal *CCNE1* amplification detection while offering a cost-effective and scalable alternative to high-coverage commercial assays. Using this single interpretable feature, CAMPfier accurately identifies samples as *CCNE1-*amplified or non-amplified alongside probability estimates.

CAMPfier was trained on a unique HGSC cfDNA dataset of 56 clinical study samples with FISH-derived *CCNE1* copy number labels that were consistent with the distribution observed at the population-level. Currently, no other cfDNA cohorts with matched FISH data have been published. FISH remains the gold-standard method for *CCNE1* amplification assessment, and grounding our classification labels at the clinically established threshold of **≥** 8 copies ensures concordance with practice standards. Stratified MCCV across 50 iterations addressed instability inherent to the limited cohort size^46^. Prediction probabilities strongly correlated with FISH-derived *CCNE1* copy number (Figure 6D), further supporting concordance between plasma-based classification and tumor biology.

Discordant samples, for which plasma and tissue classifications differed, were investigated with respect to ctDNA fraction and the temporal separation between tissue and blood collection. The three false-negative samples had ctDNA fractions below 0.04, consistent with previously reported lower limits of detection for tumor fraction estimation from copy number profiles in cfDNA (<0.03)^31,47^. For the false-positive samples, we observed an association with greater time difference between tissue and plasma collection. Tissue samples used for FISH were collected at primary surgery or diagnostic biopsy, whereas blood samples were collected across various treatment points. *CCNE1* amplification is generally considered to be an early, clonal event in HGSC development. However, although some studies report stable copy number between diagnosis and relapse, *CCNE1* status has been shown to differ between biopsies taken from different sites of both primary and relapse tumors^9,48,49^. A single-site biopsy may therefore not represent the heterogeneity of *CCNE1* copy number changes present within a tumor. Additionally, systemic treatments received between surgery and blood collection may apply selective pressures that alter the tumor’s copy number landscape, with such changes being subsequently detectable in ctDNA^50^. This would be particularly relevant to our cohort in which patients received a median of 3.5 prior lines of therapy (range = 2 – 8, Supplementary Table S1), providing ample opportunity for treatment-driven evolution to occur. However, we could not access a post-treatment tissue sample to determine whether this was the case. Taken together, these observations implicate biological factors inherent to the study design and 20 sensitivity limitations of sWGS as the primary drivers of plasma-tissue discordance rather than a model flaw.

Chromosome 19 presents well-documented challenges for copy number analysis^3,4,51^. In developing ichorCNA, Adalsteinsson and colleagues observed a downward bias in log2 copy number ratios across chromosome 19 that persisted after GC correction which led to its exclusion from parameter estimation during model training^31^. Standard PoN-based genome-wide normalisation approaches can therefore mask genuine focal copy number signals at chromosome 19^51^. As our study focused on this region, we curated our PoN to retain only samples with stable QDNAseq-derived log2 segmentation modified Z-scores centred around zero across chromosome 19 and the *CCNE1* locus. Consistent with reference-based correction strategies previously described for problematic genomic regions^52,53^, this curation preserves local copy number signal while minimising technical bias to enable reliable computation of *CCNE1* copy number in cfDNA.

Despite its emerging role as a predictive biomarker for targeted agents and enrichment in platinum-resistant HGSC, *CCNE1* amplification is not yet incorporated into routine molecular profiling in clinical practice. CAMPfier offers a non-invasive screening tool for *CCNE1* trial enrolment, with relevant utility in recurrent settings where re-biopsy is often inaccessible. As sWGS is low-cost and scalable, CAMPfier may be integrated into existing workflows for trials such as IGNITE to complement or substitute pre-screening FISH, reducing dependency on archival FFPE material^12^. CAMPfier’s ctDNA fraction-agnostic model and per-sample amplification probability estimates provide interpretability of the discrete predictions and support threshold adaptation across different clinical and laboratory settings with varying benchmarking practices. As sequencing technologies advance and new methods for ctDNA fraction estimation continue to emerge, our methods, underpinned by chromosome 19 PoN curation, would remain applicable regardless of upstream tool choice^40,53^.

Questions remain regarding the utility of *CCNE1* copy number as a biomarker of treatment response to agents for which *CCNE1-*amplification confers sensitivity, such as WEE1 and CDK2 inhibitors. While the current study was limited to single timepoints, longitudinal analyses leveraging serially collected blood samples from trials like IGNITE may further identify co-occurring or independent copy number signatures and molecular markers associated with treatment response^38,54,55^. Whether *CCNE1* amplification represents an acquired resistance mechanism also remains understudied. Reports of *CCNE1* amplification emerging post-PARP inhibitor progression suggests that amplification status may evolve in response to different systemic treatments^56^. This genomic plasticity highlights the potential value of a non-invasive plasma-based assay, such as CAMPfier, for serial *CCNE1* copy number monitoring across the treatment continuum.

## Limitations of the study

CAMPfier was developed on a small, enriched cohort in which *CCNE1* amplification prevalence (30%) exceeded reported population-level estimates (20%), introducing selection bias and contributing to a wide PPV confidence interval (46 – 88%). In additional, six samples used for model training lacked ground truth labels. Although ctDNA fractions did not differ significantly between the two clinical studies, IGNITE samples collected prior to treatment in patients with advanced-stage recurrent disease trended towards higher ctDNA fractions than AOCS samples collected across multiple treatment timepoints, reflecting inherent differences in cohort sampling strategies. Although MCCV is recommended for small cohorts, it does not substitute for independent external validation, which remains a key limitation affecting CAMPfier’s generalizability.

CAMPfier’s performance is contingent on the limits of sWGS sensitivity where at low ctDNA fractions, tumor signal may be insufficient for reliable copy number alteration calling which increases the risk of false-negatives. Laboratories implementing CAMPfier would therefore require robust ctDNA quality thresholds prior to classification. Most importantly, ground truth labels derived from single-site biopsies collected at surgery may not fully represent the clonal composition detectable in cfDNA at the time of blood collection. This is a limitation that likely contributed to both false-negative and false-positive classifications in our pre-treated cohort with long tissue-to-blood collection intervals.

ddPCR has demonstrated sensitivity for copy number quantification in HGSC and other cancers^57–59^, but its performance here was constrained by the reference locus. *RBM11* was selected as a likely stable diploid reference based on its low amplification frequency in HGSC^60,61^, yet showed high variation in log2 segmentation values across our cohort. This likely reflects the difficulty of identifying a single stable diploid reference locus in HGSC, one of the most copy number-driven cancers^62^. Multiplex assays mitigate this by quantifying the target gene against more than one control region. ddPCR assays performed on breast cancer and melanoma tumor samples have utilized up to five control regions which were compared and selected for their infrequent copy number changes^63–65^. However, this is yet to be performed on cfDNA in HGSC. Additionally, no comparable set of diploid-stable loci was identifiable in our recurrent HGSC cohort, precluding this approach and highlighting that methods requiring diploid control regions may be poorly suited to cancers with heterogeneous and pervasive CNAs.

## Conclusions

The non-invasive identification of *CCNE1* amplification from plasma addresses a critical clinical gap in HGSC, where tissue availability can be limited following NACT and in recurrent disease. CAMPfier demonstrates that accurate *CCNE1* amplification detection from cfDNA can be achieved from sWGS using a single interpretable feature. This approach is underpinned by the systematic curation of a PoN to address the analytical challenges of chromosome 19. Our proof-of-concept study provides foundational evidence for validation in larger, independent HGSC and pan-cancer cohorts where detection of *CCNE1* amplification can improve identification of eligible patients for emerging *CCNE1-*directed therapies.

## Supplementary information

Document S1. Supplementary methods and figures S1-S8

Document S2. Supplementary tables 1-7

Figure and table list

## Supplementary figures

S1 IGNITE trial schematic

S2 Copy number profile of representative healthy cfDNA sample

S3 cfDNA sequencing metrics

S4 Bootstrapped comparison of log2 segmentation values between amplified and non-amplified cfDNA samples

S5 sWGS quality-control parameters

S6 ddPCR-derived *CCNE1* copy number

S7 Model performance with ctDNA fraction as an interactive term

## Supplementary tables

1 Cohort clinical characteristics

2 GMM fitting parameters

3 Per sample GMM=2 component classification and probabilities

4 Cohort sequencing metrics

5 sWGS copy number analysis results

6 ddPCR-derived *CCNE1* copy number

7 CAMPfier prediction and probabilities

## Methods

### 1. Ethics information for plasma samples and sequencing data

Sequencing data were generated at the Peter MacCallum Cancer Centre (PMCC) from 44 patients with ovarian cancer enrolled in either the IGNITE clinical trial (ACTRN12619001185156) and the Australian Ovarian Cancer Study (AOCS). Ethics approval was obtained from the PMCC Human Research Ethics Committee for patient recruitment, sample collection and the research studies, with written informed consent obtained from all participants (HREC nos. 16/161, 22/114, 16/155, 19/167). Ovarian cancer patients were diagnosed between 2011 and 2023 and recruited through their treating hospital within Australia. All patients were staged according to the International Federation of Gynaecologic and Obstetrics (FIGO) criteria. The 10X sWGS dataset of plasma cfDNA from 67 healthy control patients was accessed from the European Genome-phenome Archive (EGA; accession number EGAS00001007593) and downsampled to 3X to reflect the coverage achieved by the HGSC cohort.

### 2. Cohort information

#### IGNITE Clinical Trial

IGNITE was a multicentre, non-randomised phase II study that assessed the efficacy of oral adavosertib in patients with recurrent HGSC whose tumors over-expressed CyclinE1, with and without *CCNE1* copy number amplification (Supplementary Fig. S1). Patients were pre-screened and archival FFPE tumor specimens were assessed by the PMCC Anatomical Pathology Clinical Trials Laboratory for *CCNE1* copy number using Fluorescent In-Situ Hybridisation (FISH) and protein expression using immunohistochemistry (IHC)^12^.

The 80 patients were stratified into two cohorts:

- Cohort 1 (n=21): Cyclin E1 over-expressed (H-score > 50) and amplified (≥ 8 copies per nuclei or the *CCNE1/CEN19* ratio was ≥ 3.0.).

- Cohort 2 (n=59): Cyclin E1 over-expressed and non-amplified

20 plasma samples from 20 patients enrolled in the IGNITE clinical trial were included: 14 from Cohort 1 (*CCNE1-*amplified with ≥ 8 copies per nuclei) and 6 patients from Cohort 2 (non-amplified). All blood samples were collected prior to treatment commencement at the Screening timepoint.

#### Australian Ovarian Cancer Study

36 plasma samples from 24 patients with *BRCA1/2* germline mutations enrolled in AOCS were included. Samples were collected at various timepoints during treatment, with 12 patients contributing two samples, collected more than 12 months apart, and 12 patients contributed one.

### 3. Cyclin E1 Immunohistochemistry (IHC) and fluorescence in-situ hybridisation (FISH)

*CCNE1* FISH and IHC was performed on archival FFPE tumor tissue from 19/24 AOCS patients by the PMCC Anatomical Pathology Clinical Trials Laboratory for this study using the IGNITE pre-screening protocol. Briefly, cyclin E1 protein expression was examined with the anti-Cyclin E1 antibody (clone HE12; Merck Millipore, Cat# 05-363) using the OptiView DAB IHC Detection Kit (Roche, Cat# 06396500001) on the BenchMark ULTRA instrument (Ventana). Expression was scored using previously described H-score criteria^36^. *CCNE1* copy number was assessed using the *CCNE1/CEN19p* FISH probe (Abnova, Cat#FG0013). At least 50 tumor nuclei per sample were scored by a pathologist and the amplification thresholds described above were applied.

### 4. Blood collection and plasma isolation

Up to 9mL of whole blood was collected in Streck Cell-Free DNA Blood Collection Tubes (IGNITE) or K2EDTA Blood Collection Tubes (AOCS) and processed on the same day as collection. IGNITE plasma was separated by centrifugation at 1500 rpm for 15 minutes at room temperature. AOCS samples underwent two centrifucation steps at 1600rpm for 10 minutes and then at 4000rpm for 10 minutes. Plasma was stored at -80°C until cfDNA extraction.

### 5. cfDNA extraction

cfDNA was extracted from 1.45 – 3.25mL of plasma using the QIAamp Circulating Nucleic Acid kit (Qiagen) on the QIAvac vacuum system (Qiagen) according to the manufacturer’s instructions. cfDNA concentration was quantified using the Cell-free DNA ScreenTape on the TapeStation system analyser (Agilent Technologies).

### 6. cfDNA library preparation

Libraries were prepared from 2-35ng of cfDNA according to manufacturer’s protocols. The NEBNext® UltraTM II DNA Library Prep Kit (New Englands Biolabs) was used for the IGNITE samples and the SureSelectXT Low Input Library Prep (Agilent Technologies), without target enrichment, for AOCS samples. Libraries from each cohort were pooled separately and sequenced on either the Nextseq2000 platform (Illumina) or NovaSeq X. (Illumina) using 100 bp paired-end reads, with a target genome-wide sequencing depth of 5X.

### 7. Shallow whole genome sequencing data analysis

Paired-end sequencing reads from all cfDNA samples were processed using a custom bioinformatics pipeline (https://github.com/PMCC-CancerGenomicsTRC/pmcc-cg-trc-generalalignment.git). Briefly, reads were aligned to the human reference genome (version GRCh38) with BWA-MEM with alternate-contig aware mapping (ALT-aware)^66^. BAMS were merged, sorted, indexed and duplicates were marked using the Picard and samtools software suite (mergesamfiles, samtools sort/index, markduplicates)^67^.

Mapped reads were filtered to remove secondary alignment reads and those with mapping quality < 20 were discarded. Filtered BAM files were then transformed into Wiggle (.wig) files with readCounter (HMMcopy software package, https://github.com/shahcompbio/hmmcopy_utils) using a bin size of 1Mb. Wig files were used as input for ichorCNA while filtered BAM files were used to run QDNAseq as per the methods below.

### 8. ctDNA fraction estimation

ctDNA fraction was estimated using ichorCNA^31^ (v0.6.0, R v4.2 https://github.com/broadinstitute/ichorCNA). The normal reference dataset was used to create a panel of normal (PoN, n = 67) to normalise our sample data and correct for systematic biases not previously corrected via GC-content correction. Analysis was performed across the autosomal genome (--chromosome) with a window size of 1 Mb (--window) and centromeric regions were filtered based on gap coordinates extracted from UCSC (University of California Santa Cruz Genomics Institute Genome Browser, https://genome.ucsc.edu/cgi-bin/hgTables). Default values were used for all other parameters.

### 9. Copy number analysis

QDNAseq^35^ (v1.42.0, https://bioconductor.org/packages/QDNAseq) was used to calculate log2 segmentation values from BAM inputs using 100 kb windows (--bin_size) for all cfDNA samples.

#### Panel of normal curation

To ensure the normal reference dataset appropriately reflected the expected diploid copy number at the *CCNE1* locus (*CCNE1* bin: *chr19:29800001-29900000*), we curated the PoN by applying two sequential filtering processes. First, we then generated 100 kb reference bins for all 67 PoN samples using QDNAseq (createBins) and the reference genome (version GRCh38). Our goal was to then explore the distribution of modified Z-scores derived from copy number ratios in the normal reference set across all 100 kb bins on chromosome 19.

#### Filtering process 1

The initial dataset (n = 67) was randomly split into a training set (n = 50) and test set (n = 17) for 10 iterations (random seed = 4215). For each sample and bin on chromosome 19, we calculated a modified z-scores using the following formula:

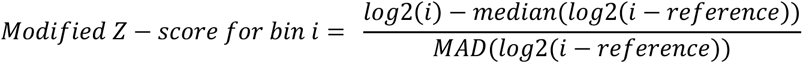

where:

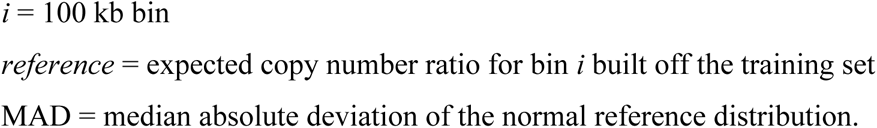

Eight samples were omitted based on the following criteria (Figure 3A,B):

1. *CCNE1* bin modified Z-score ≥ 2 or ≤ -2 in more than 4 iterations

2. Median modified Z-score across entire chromosome 19 ≥ 2 or ≤ -2 in more than 4 iterations

#### Filtering process 2

The remaining dataset (n = 59) was repartitioned into a fixed training set (n = 49) and a test set (n = 10). To evaluate sample stability, we performed another 10 iterations of subsampling. While the test set remained fixed, a random subset of 40 samples was drawn from the training set for each iteration (random seed = 4910). Visualisation of modified Z-scores across the iterations showed two characteristics:

1. *CCNE1* bin modified Z-scores stabilized around 0

2. Modified Z-scores across other bins on chromosome 19 show variability in their distribution.

Therefore, samples with a *CCNE1* modified Z-score that were classified as an outlier in two or more iterations were removed. Representative samples demonstrating features of retained and excluded samples are shown in Figure 3C-E.

#### Deriving CCNE1 log2 segmentation values

The final curated PoN (n = 57) was used to normalize QDNAseq-derived read counts for each 100 kb bin in the HGSC samples. Bins with low mapping quality (<20), high technical variability (median residual >4.0) and blacklisted regions identified from ENCODE^68^ were filtered out. Normalized read counts at the *CCNE1* bin were log2-transformed after outlier smoothing was performed (smoothOutlierBins) and segmented to produce log2 segmentation values.

### 10. Cell line DNA isolation

Genomic DNA was isolated from three ovarian cancer cell lines derived from AOCS participant ascites samples: the *CCNE1-*amplified HGSC lines AMP_CL-A and AMP_CL-B, and the non-amplified low-grade line AOCS2, using the DNeasy Blood and Tissue kit (QIAGEN). DNA was quantified using the Qubit dsDNA BR assay (Invitrogen).

### 11. Limit of detection testing

The cell lines; AMP_CL-A, AMP_CL-B and AOCS2 were used to create a dilution series, representing different ctDNA proportions in cfDNA to determine the limit of detection for sWGS and ddPCR assays. Genomic DNA was sheared using the ME220 Focused-ultrasonicator (Covaris) protocol for 130uL tubes for a total shear time of 345s to achieve a fragment peak around 167 bp (similar to expected mono-nucleosome DNA length in cfDNA). Sheared DNA from AMP_CL-A (*CCNE1* = 20 copies) and AMP_CL-B (*CCNE1 =* 8 copies), respectively) were spiked at increasing proportions of 0%, 1%, 5%, 10%, 20% and 100% into DNA from AOCS2 (*CCNE1 =* 2 copies). 15-25 ng of each admixture (AMP_CL-A:AOCS2 and AMP_CL-B:AOCS2) was used for library preparation and sWGS to a mean 3.5X coverage (Supplementary Table S4). Samples were processed in the same manner as cfDNA samples to estimate tumor fraction and copy number.

### 12. Model training and performance evaluation

We trained a logistic regression model to predict amplification status from log2 segmentation values with and without ctDNA fraction as an interactive term using the tidymodels^69^ workflow (v1.4.1). Data splits were stratified by amplification status to preserve group proportions. Model performance was evaluated using Monte Carlo cross-validation with 50 random splits consisting of a training set (n=45) and testing set (n=11). Across each iteration, ROC AUC, accuracy, sensitivity and specificity were computed using the pROC^70^ package (v1.19.0.1) and an aggregate AUC was determined. The final probability threshold was selected from the ROC curve using pROC’s “best” criterion (Youden’s J) which maximises the sum of sensitivity and specificity. At this threshold, the confusion matrix and associated summary statistics (accuracy, PPV and NPV) were generated using the caret package^71^ (v7.0-1).

### 13. Statistical analysis

Statistical analysis was conducted using R software version 4.4.0 (R Foundation for Statistical Computing http://www.r-project.org/). Population testing methods are described further in the Supplementary Methods.

## 14. Data Availability

ICGC dataset: previously published WGS data generated as part of the ICGC Ovarian Cancer project are available from the European Genome-phenome Archive (EGA) repository (https://ega-archive.org) as a single bam file for each sample type (tumor/normal), under accession code EGAD00001000877. TCGA-OV dataset: Precomputed TCGA OV SNP data (Data Type = Gene Level Copy Number; ASCAT2) are available from the Genomic Data Commons (TCGA project) data portal (https://portal.gdc.cancer.gov/).

## Acknowledgements

This work was conducted with support from AstraZeneca UK Pty Ltd and by the Commonwealth through an Australian Government Research Training Program Scholarship (doi.org/10.82133/C42F-K220). We wish to thank the IGNITE clinical study sponsor, the Australian New Zealand Gynaecological Oncology Group (ANZGOG) and all clinical trial staff at participating centres. We would like to acknowledge the Molecular Genomics Core (RRID:SCR_025695, Peter MacCallum Cancer Centre) and Australian Genome Research Facility (AGRF) who performed all the sequencing described in the study. We thank the data management teams at the Centre for Biostatistics and Clinical Trials (BaCT) and the Australian Ovarian Cancer Study (AOCS; Peter MacCallum Cancer Centre) for providing the clinical data and specimens used in this study. We extend our appreciation to Mathias Bressel from BACT who provided the clinical data for the IGNITE trial patients and to Joy Hendley, Dinuka Ariyaratne, Sian Fereday, Leanne Bowes, Linh Nguyen and Nadia Traficante from AOCS. We are thankful to the Bowtell laboratory(Peter MacCallum Cancer Centre) and AOCS for generously donating the cell lines used in this study: AOCS2, AMP_CL-A and AMP_CL-B. We also thank Ashley Weir for her wisdom and insights during the writing of this work. Finally, we are incredibly grateful for the patients and caregivers who contributed biospecimens as part of the IGNITE and AOCS clinical studies.

## Author Contributions

Conceptualization, E.L.C., G.A-Y., D.D.L.B.;

Data curation, T.H., M.M.Y., D.H., L.T., A.P., W.F.;

Formal analysis, T.H., M.M.Y., D.H., A.P., W.F.;

Funding acquisition, E.L.C., G.A-Y.;

Investigation, T.H., M.M.Y., D.H, L.T., C.M., K.K., L.K.;

Methodology, T.H., E.L.C., G.A-Y, S.Q.W., M.M.Y;

Project administration, T.H., E.L.C., G.A-Y., M.M.Y., S.Q.W;

Resources, T.H., L.T., E.L.C., G.A-Y., S.Q.W., S-J.D., D.D.L.B.;

Software, M.M.Y., D.H., A.P., W.F.;

Supervision, E.C., G.A-Y., S.Q.W., M.M.Y.;

Validation, T.H., M.M.Y., D.H., A.P., W.F.;

Visualization, T.H., M.M.Y., D.H.;

Writing – original draft, T.H., E.L.C., G.A-Y.;

Writing – review & editing, all authors.

## Declaration of generative AI and AI-assisted technologies in the writing process

Claude Opus 5.5 (Anthropic) was used to assist in the preparation of this work to correct grammatical errors and improve upon sentence structures. In instances where AI-assistance was used, responses were carefully considered and reviewed by the authors who take complete ownership and responsibility over the writing.

