## Supplemental Document for "CAMPfier: A Plasma-based Logistic Regression Model for Cyclin E1 Amplification Detection in High-Grade Serous Ovarian Carcinoma"

### Supplementary Methods

#### 1. Digital droplet PCR (ddPCR), Related to Figure 4

Absolute *CCNE1* copy number was quantified in cfDNA from a subset of plasma samples (n=11) using the QX200 Droplet Digital PCR System (Bio-Rad). Primers and probes for *CCNE1* (target gene on chromosome 19) and for RNA Binding Protein *RBM11* (control gene on chromosome 21) were obtained from Bio-Rad (*CCNE1* probe dHsaCP1000012, *RBM11* probe dHsaCP2506724). For each reaction, 5μL of restriction digested DNA was mixed with 2X ddPCR Supermix (Bio-Rad) and primer probes for both *CCNE1* (FAM probe) and *RBM11* (HEX probe) to a final volume of 25μL. No-template negative controls were included on every plate and two replicates were performed for each sample. Samples were partitioned into ~20,000 droplets on the QX200 Automated Droplet Generator (Bio-Rad) and amplified in a thermal cycler with an annealing temperature of 55°C for 40 cycles. Droplets were read using the QX200 Droplet reader (Bio-Rad) and *CCNE1* copy number in cfDNA was calculated using the formula described by the manufacturer: the ratio of *CCNE1* concentration (target) to the *RBM11* concentration (reference), multiplied by the *RBM11* copy number in the genome[1]. To calculate the tumor-derived *CCNE1* copy number, we took the *CCNE1* copy number in cfDNA value and corrected for tumor fraction using the formula below adapted from Wu et al[2].

$$CCNE1\ copies\ (\text{tumor}) = \frac{CCNE1\ \text{copies (cfDNA)} - 2\ (1 - Fraction(tumour))}{Fraction\ (tumour)}$$

Where *Fraction(tumor)* is the ctDNA fraction of the matching sWGS sample estimated by ichorCNA. Two assumptions were made: 1) the tumor consists of a single clone and *CCNE1* copy number represents a tumor-wide average and 2) *RBM11* is diploid (CN = 2) in all HGSC samples.

#### 2. Single-nucleotide polymorphism (SNP) arrays, Related to Figure 2

To determine the total copy number (TCN) of the cell lines; AMP_CL-A and AMP_CL-B, unsheared genomic DNA was assayed on the Infinium OmniExpress-24 arrays (Illumina) at the Australian Genome Research Facility (AGRF). Data were processed using the Illumina Genotyping module 2.0.3 software in Genome Studio 2.0.3 with default manufacturer settings, the Illumina humanomniexpress-24-v1-1-a manifest and the humanomniexpress-24-v1-1-acluster-file cluster file, to calculate B-allele frequencies (BAF) and log R ratios (logR). Allele-specific copy number profiles were generated using ASCAT[3] in tumor-only mode, without matched germline data. *CCNE1* TCN was calculated as the sum of the major and minor allele copy numbers of the ASCAT segment overlapping *CCNE1* (GRCh37 annotation*).*

#### 3. Statistical analysis

##### Population Testing

*IGNITE and AOCS cohort, Related to Figure 1*

Prior to integrating the IGNITE and AOCS datasets, Welch’s two-sample t-tests compared median fragment length, ichorCNA-derived ctDNA fraction and mean coverage between the two cohorts.

*CCNE1 copy number across cfDNA cohort, ICGC and TCGA-OV, Related to Figure 2*

Absolute total copy number (TCN) at the *CCNE1* locus was derived from the TCGA-OV SNP and ICGC WGS datasets. For TCGA-OV, TCN was calculated as the sum of major and minor allele copy numbers (nMajor + nMinor) from ASCAT2 segmentation of SNP array data. For the ICGC dataset, absolute TCN was obtained directly from per-segment FACETS estimates called on matched tumor and normal tissue WGS data, as previously described by Garsed et al[4]. For both cohorts, *CCNE1* copy number was taken as the TCN of the segment overlapping the *CCNE1* locus. For our cfDNA cohort the tumor FISH-derived mean copy number per cell was used.

A univariate Gaussian mixture model with variable variance components (model V) was independently fitted to the TCN data from TCGA-OV, ICGC and our cohort to characterise population-level *CCNE1* copy number patterns. Model V demonstrated better performance over model E (equal variance components) as expected for TCN data where amplified and non-amplified clusters are expected to differ in variance (Figure 1D). This was performed using the mclust[5] package in R. Model selection was guided by Bayesian Information Criterion (BIC) which identified two components as optimal ($G = 2$) across all three cohorts. We note that for our internal cohort, three components ($G = 3$) produced a marginally higher BIC ($\Delta\text{BIC} = 0.25$, Table S2-S3, Figure S8). This difference provides no meaningful evidence for the additional component so two components were retained for cross-cohort comparisons.

*Normality testing on the PoN reference dataset, Related to Figure 3*

Normality of the healthy PoN sample distribution ($n = 67$) prior to curation was assessed using the Shapiro-Wilk (SW) and Kolmogorov-Smirnov (KS) tests.

##### *Amplified and non-amplified groups, Related to Figure 4*

To test whether *CCNE1* log2 segmentation values differed between tissue-defined (FISH) amplified and non-amplified samples prior to model training, a one-sided two-sample t-test was conducted.

$$H_0 = mean_{amp} = mean_{non-amp}$$

$$H_1 = mean_{amp} > mean_{non-amp}$$

$$Tstatistic = \frac{mean_{amp} - mean_{non-amp}}{standard\ error\ of\ difference}$$

Non-parametric bootstrapping with replacement sampling (R = 1000, seed =33) was performed to compute the confidence interval (BCa 95%) of the t-statistic.

##### *Equality of variance testing, Related to Figure 4*

We used the Levene’s test to assess the equality of variances for *RBM11* log2 segmentation values across the HGSC (n = 56) and PoN cfDNA (n = 67) cohorts.

#### Supplementary Figures

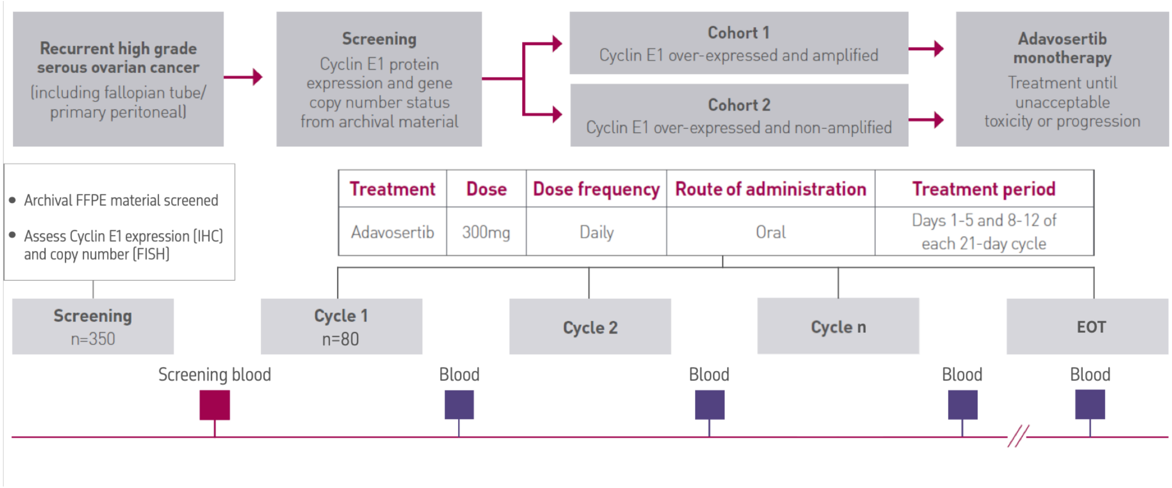


**Figure S1. IGNITE trial schematic, Related to Figure 1**

Top: IGNITE screened 350 patients and recruited 80 with recurrent HGSC and cyclin E1 protein over-expression, with and without *CCNE1* copy number amplification. Patients were stratified into two cohorts receiving adavosertib monotherapy: Cohort 1 (n=21) cyclin E1 over-expressed (H-score > 50) and amplified (≥8 copies per nuclei or *CCNE1/CEN19* ratio was ≥ 3.0); and Cohort 2 (n=59) cyclinE1 over-expressed and non-amplified. Bottom: Blood samples analyzed in this study were collected at screening (red square), prior to treatment initiation. Additional blood samples (purple square) were collected at timepoints indicated until end of treatment (EOT).

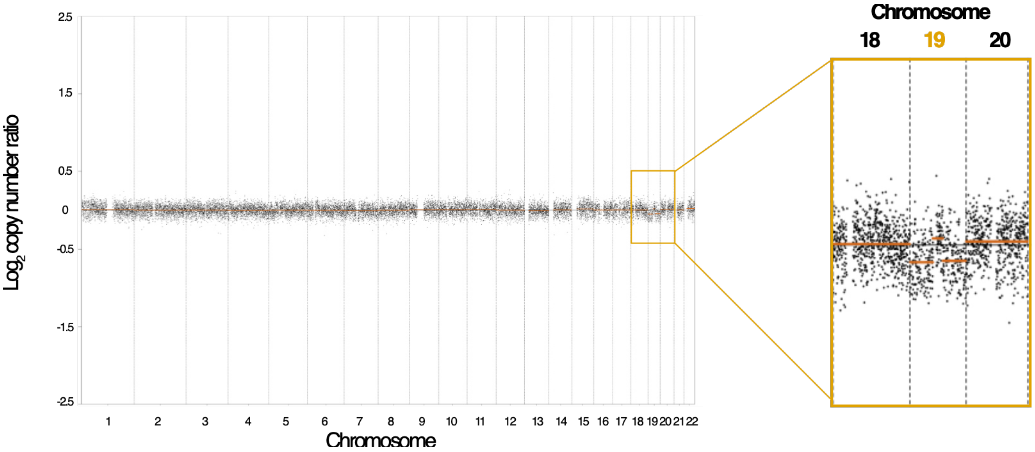



**Figure S2. Copy number profile of representative healthy cfDNA sample, Related to Figure 3**

Genome-wide QDNAseq-derived copy number profile of a representative healthy (cancer-free) cfDNA sample from the panel of normals (PoN). Each point represents the log2 copy number (CN) ratio of a 100 kb bin along the genome and the orange horizontal lines indicate segment means. The inset shows the magnified view of chromosomes 18-20, highlighting the systematic reduction in log2 CN ratios across chromosome 19.

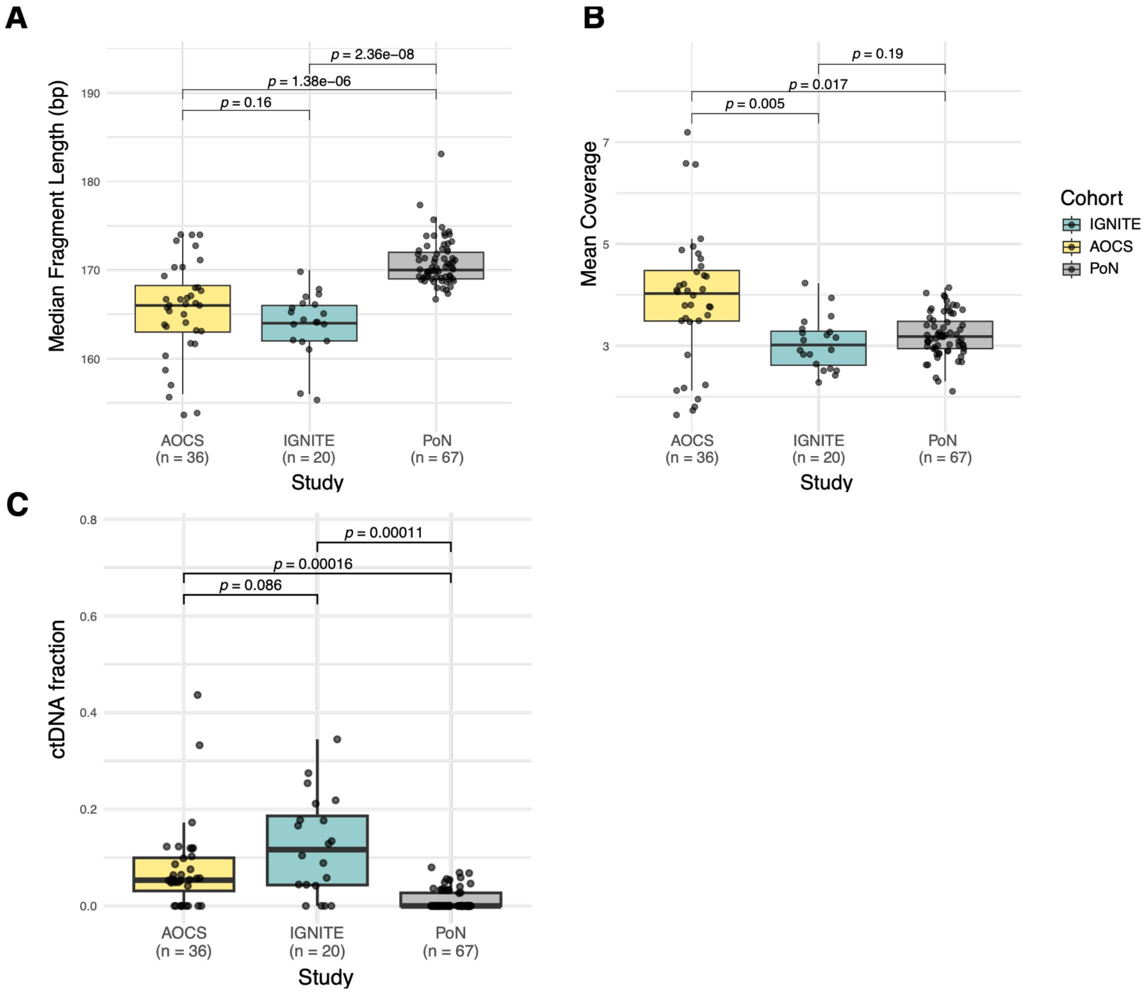


**Figure S3. cfDNA sequencing metrics, Related to Cohort Integration**

cfDNA sequencing metrics stratified by cohort (AOCS, yellow; IGNITE, teal; PoN, gray). (A) Median fragment length (base pairs (bp), AOCS vs IGNITE, $p = 0.16$). (B) Mean coverage (AOCS vs IGNITE, $p = 0.005$). (C) ctDNA fraction estimated by ichorCNA (AOCS vs IGNITE, $p = 0.086$). Each point represents one cfDNA sample. The centre line of the boxplots represents the median and box boundaries represent the interquartile range. Whiskers extend to the most extreme values within 1.5 times the interquartile range. Welch’s two sample t-test compared AOCS, IGNITE and PoN cohorts for each metric.

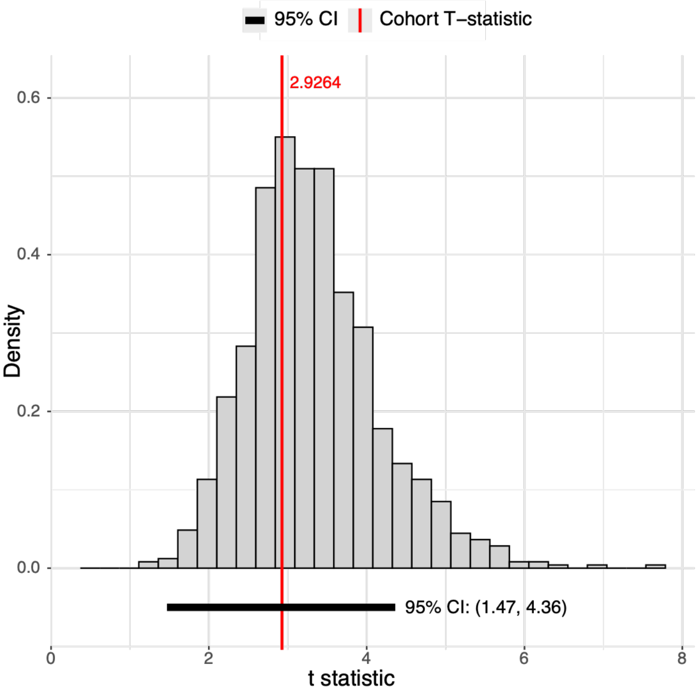


**Figure S4. Bootstrapped comparison of log2 segmentation values between amplified and non-amplified cfDNA samples, Related to Figure 4**

Distribution of t-statistic from 1,000 bootstrap iterations of a one-sided Welch’s t-test comparing *CCNE1* log2 segmentation values between tissue-defined amplified and non-amplified samples. The observed cohort t-statistic ($t = 2.93$) is marked by the red vertical line and the bootstrapped BCa 95% confidence interval (1.47 – 4.36) by the horizontal black segment.

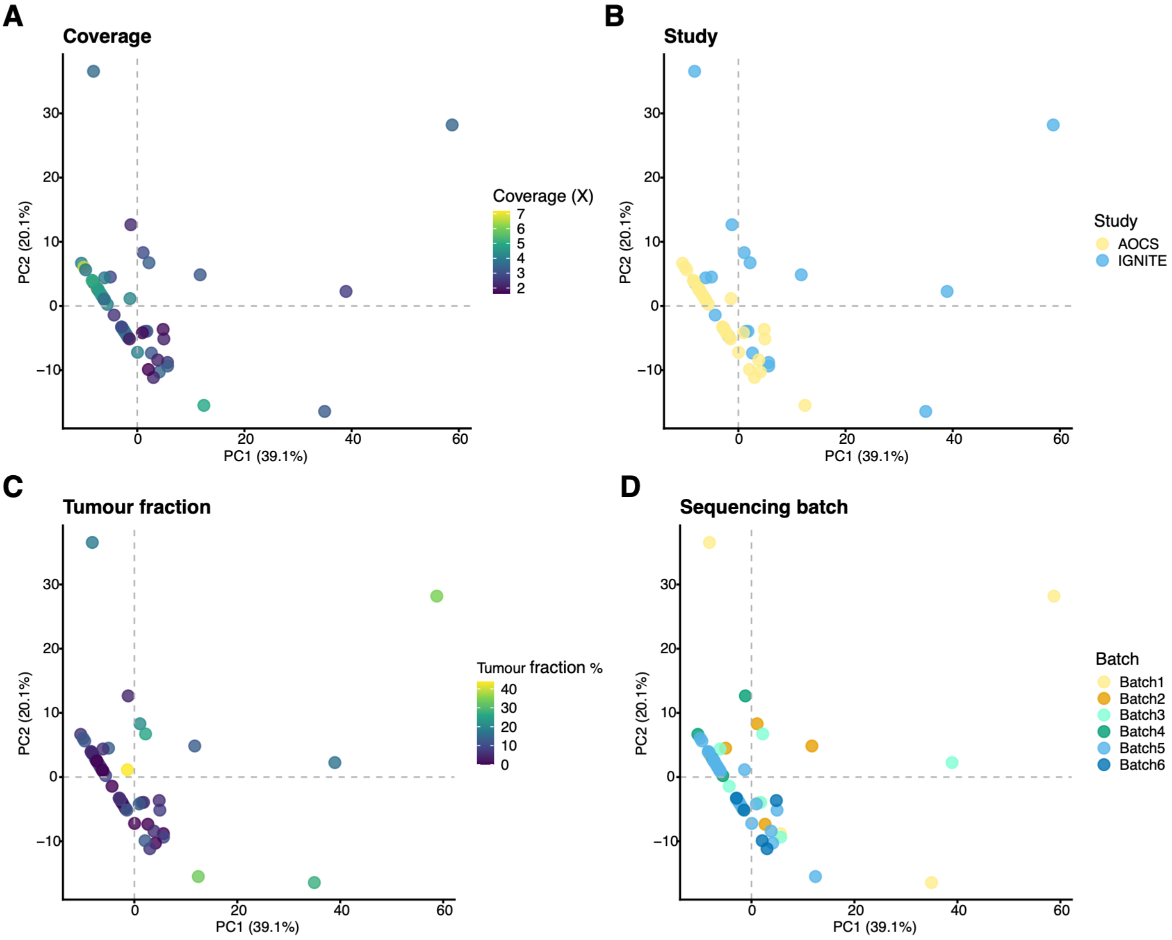


**Figure S5. sWGS quality-control parameters, Related to Figure 4**

Principal component analysis (PCA) of log2 segmentation values across chromosome 19 for cfDNA cohort (n=56) samples to assess for sources of variance. Each panel shows the same PCA plot with samples colored by the examined QC parameters: (A) mean coverage, (B) study cohort, (C) ctDNA fraction and (D) sequencing batch.

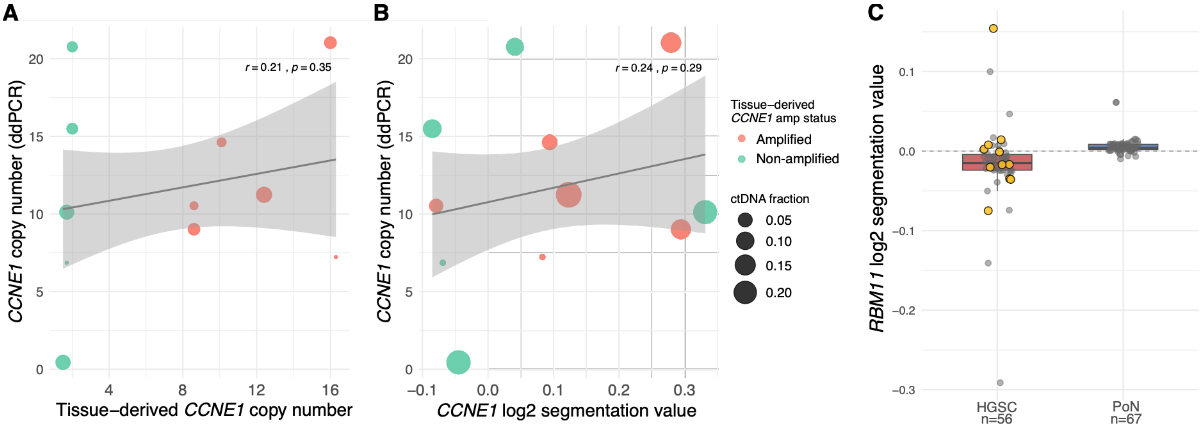


**Figure S6. ddPCR quantification of *CCNE1* and *RBM11* reference-gene copy number, Related to Figure 4**

No significant correlation was observed between ddPCR-derived copy number (n = 11 cfDNA samples) and matched (A) tissue-derived *CCNE1* copy number (Pearson’s $r = 0.095$, $p=0.67$) or (B) sWGS log2 segmentation values ($r = 0.29$, $p = 0.20$). Points are colored by tissue-derived *CCNE1* amplification status (amplified, red; non-amplified, green) and sized by ctDNA fraction from ichorCNA. The shaded region represents the 95% confidence interval of the linear regression fit. (C) The ddPCR reference gene, *RBM11,* showed significantly greater variance in sWGS log2 segmentation values across HGSC cfDNA samples than in healthy PoN samples (IQR = 0.020 vs 0.0065; Levene’s test for equality of variance, $p = 0.001$). Yellow points highlight the 11 samples used in the ddPCR pilot experiment. The center line represents the median and box boundaries represent the interquartile range. Whiskers extend to the most extreme values within 1.5 times the interquartile range.

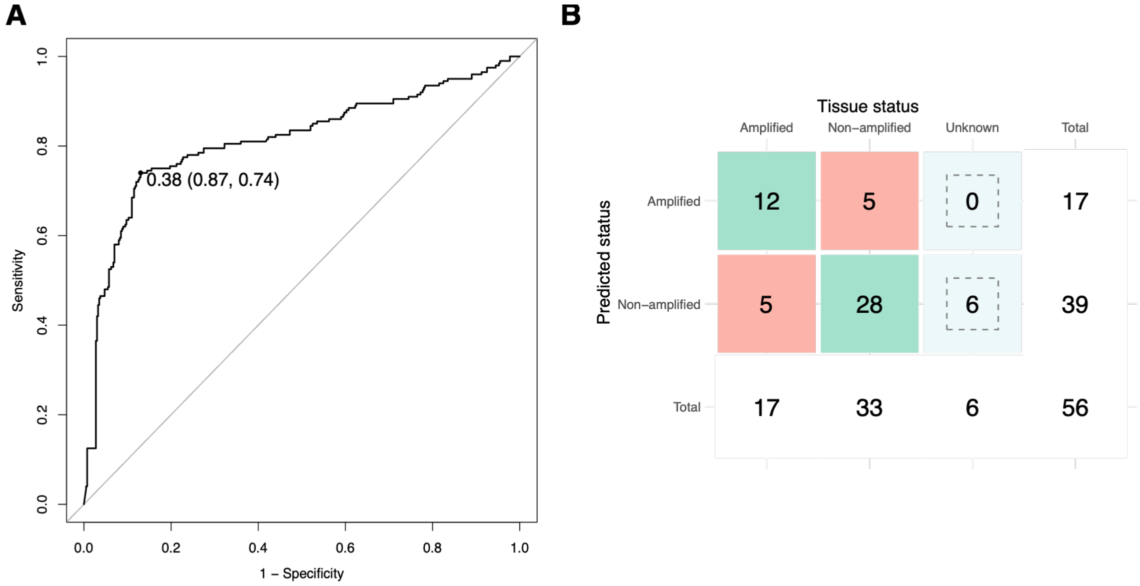


| | Tissue status | | | |
| --- | --- | --- | --- | --- |
| Predicted status | Amplified | Non–amplified | Unknown | Total |
| Amplified | 12 | 5 | 0 | 17 |
| Non–amplified | 5 | 28 | 6 | 39 |
| Total | 17 | 33 | 6 | 56 |

**Figure S7. Model performance with ctDNA fraction as an interactive term, Related to Figure 5**

(A) Aggregated receiver operating characteristic (ROC) curve across 50 Monte Carlo cross-validation iterations for a logistic regression model trained with *CCNE1* log2 segmentation values as the primary feature and ctDNA fraction as an interaction term, evaluated for discriminating CCNE1-amplified from non-amplified HGSC cfDNA samples (n = 56; AUC = 0.81; sensitivity = 74% and specificity = 87% at the optimal probability threshold (OPT) of 0.38).

(B) Confusion matrix of model predictions at the OPT versus tissue-derived amplification labels across cfDNA cohort (true positives and negatives, green; false positives and negatives, red). The six samples without tissue FISH (gray) were retained for model training but excluded from performance evaluations.

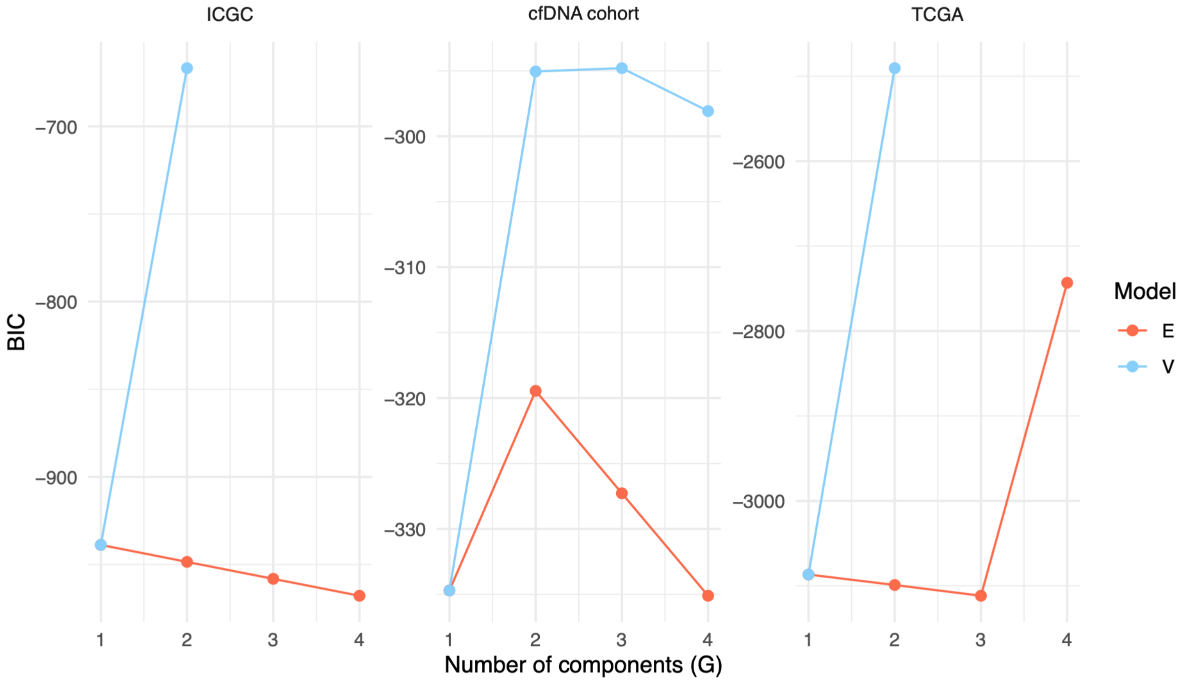



**Figure S8. Gaussian Mixture Model selection by Bayesian Information Criterion (BIC), Related to Supplementary Methods**

BIC across mixture components ($G = 1 – 4$) under the equal (E, orange) and variable variance (V, blue) model, fitted independently to *CCNE1* total copy number in ICGC, TCGA-OV and cfDNA cohort. BIC was optimized at $G = 2$ in all two out of three cohorts, supporting a two-component (non-amplified vs amplified) structure. For the cfDNA cohort (middle), $G = 3$ gave only a marginally higher BIC ($\Delta BIC = 0.25$).
